# Significant Decline in Maternal Mortality Alongside Health Systems Strengthening in a High-burden District in Madagascar, 2014–2023

**DOI:** 10.64898/2026.12.22.26371130

**Authors:** Ann C. Miller, Andres Garchitorena, Karen Finnegan, Hobisoa Razanadranaivo, Fabian Reitzug, Samuel Andrianambinina, Michelle V. Evans, Marius Randriamanambintsoa, Benedicte Razafinjato, Felana Ihantamalala, Tolojanahary Tsantanambinintsoa, Cléo Jakia Velontafa, Jacques Aubin Kotchofa, Rado Rakotonanahary, Sarah-Anne Barriault, Vero Ramanandraitsiory, Miary Toky H Rajoelina, Laura F. Cordier, Matthew H. Bonds

## Abstract

**Introduction:** Madagascar has high maternal mortality; in 2014, the Ministry of Public Health (MoPH) committed to reducing from an estimated 478/100,000 live births. That year, MoPH and a health care NGO partnered to strengthen the health system (HSS) of a rural district at hospital, health center, and community levels. Existing evidence on maternal mortality relies on descriptive country-level trends, lacking a true baseline, and unable to evaluate district-level interventions. Here, we estimate changes in maternal mortality across the district over the first 9 years (2014–2023) of this HSS initiative, using a true baseline.

**Methods:** We estimated maternal mortality ratios from two population-representative household surveys (2014, 2023) in Ifanadiana District, modeled on Demographic and Health Surveys. Face-to-face interviews with women (15-49) and men (15-59) used standardized DHS-style questionnaires. Using the direct sisterhood method, we calculated weighted estimates of maternal mortality (deaths during pregnancy, intrapartum, or within two months postpartum), and percentile bootstrap confidence intervals of these and their differences. Intervals of the difference excluding zero were considered statistically significant. We estimated the contribution of fertility changes to maternal mortality ratio (MMR) change using counterfactual decomposition.

**Results:** In the 2014 survey, 1573 women reported 3122 sisters aged 15-49 at interview or, if deceased, at death. In 2023, 1594 women reported 3124 sisters by the same criteria. Estimated maternal mortality ratios fell between 2014-2023 from 1413/100,000 live births (95% CI 918-1818) to 606/100,000 (305-945); a statistically significant decline (807; 201-1280). Decomposition analysis showed that 96.5% of the decline was due to non-fertility factors. Maternal mortality rates (per 1000 reproductive-age women) fell from 2.62 to 1.02.

**Conclusion:** A rural, low-resource district of Madagascar saw statistically significant declines in maternal mortality at the population level over 9 years, following deployment of an integrated, multilevel HSS collaboration between a healthcare NGO and the MoPH.

**What is already known on this topic:**

- Though investments in maternal health, including expanding access to antenatal care, family planning, and skilled delivery, have contributed to reductions in maternal mortality in many countries, the world is not on track to achieve SDG 3.1.
- Evidence of reductions in maternal mortality relies largely on descriptive national-level trends. There is little direct evidence of substantial reductions in maternal mortality at the population level following health system strengthening in low-resource settings.
- In Ifanadiana District, Madagascar, there is strong evidence that integrated HSS intervention has increased coverage of maternal and child health services and reduced child mortality.

**What this study adds:**

- This study provides a rare assessment of changes in maternal mortality at the district level in sub-Saharan Africa, using population-representative household surveys conducted before the initiation of the HSS intervention in 2014 and nine years later in 2023.
- We document a statistically significant (57%) reduction in the maternal mortality ratio, coinciding with the implementation of the HSS intervention. This is a larger decline than we have found in any other reports of maternal mortality over the same time period anywhere in Africa, including at the national-level in Madagascar.

**How this study might affect research, practice or policy:**

- Although the study does not establish causality, the magnitude and statistical significance of the decline in maternal mortality add to the evidence supporting sustained, integrated health system strengthening as a strategy for improving maternal survival in high-burden settings.
- Population-based evaluations of HSS should more routinely incorporate measures of maternal mortality to build an evidence base at the geographic scale at which interventions are implemented.

## INTRODUCTION

Reducing maternal mortality has been a priority for the global health community for decades, represented in both the Millennium Development Goals (MDG 5) and the Sustainable Development Goals (SDG) (1,2). SDG 3.1 targets a reduction in maternal mortality ratio (MMR) to 70/100,000 by 2030. Although the world as a whole is not on track to meet the SDG target by 2030 (3), maternal mortality rates (deaths from maternal causes in reproductive age women/1000 reproductive age women) and maternal mortality ratios (deaths from maternal causes in reproductive age women/100,000 live births) in many countries have dropped. In addition to broader socioeconomic factors, this is attributed to a combination of increased access to maternity care and reduced fertility rates, both often attributable to strengthened health systems (3,4). Despite many reports of this progress (5–7) (including positive outliers that are on track to meet SDG 3.1 (7)), very few comparisons exist in the published literature that feature a formal statistical analysis of reduction of MMRs in response to HSS within low- and middle-income countries (LMICs), where there is the greatest potential for progress.

Our existing understanding of maternal mortality relies primarily on descriptive assessments of country-level mortality trends(7). Reasons for the lack of more formal analyses of maternal mortality are generally due to slow incremental changes combined with low sample sizes. With relatively low crude maternal mortality events, confidence intervals surrounding estimates within a study population are often too wide (usually +/- >15%) to estimate reductions with statistical confidence (8,9). Additionally, national-level reductions tend to be concentrated in urban areas and obscure lower levels of success in disadvantaged, often rural, populations within a country(5). At a subnational level, there are a growing number of initiatives within African countries focused on improving maternal and child health services( ex: 10,11), and measuring corresponding population level health impacts, but maternal mortality rates are rarely reported for the reasons stated above. While health systems strengthening (HSS) initiatives are expected to improve local maternal health outcomes, no population-representative formal statistical analyses at a subnational level demonstrate evidence of reduced maternal mortality in sub-Saharan Africa within the context of such initiatives.

Madagascar has suffered particularly high rates of maternal mortality with a gradual decline over recent decades. In 2014, the Ministry of Public Health (MoPH) introduced a roadmap to reduce maternal mortality from an estimated 478/100,000 to 300/100,000 live births in 5 years. At that time, a new partnership between the Madagascar MoPH and a health care NGO was launched to strengthen the health system of a rural district in southeastern Madagascar at all levels of care (hospital, health centers, community health). To evaluate the impact of this initiative over time and learn transferrable lessons from this model health district, a longitudinal cohort study was initiated that included district-representative estimates of health service coverage, as well as maternal and child mortality rates, with a true baseline (12,13). Analyses of those cohort data have shown substantial improvements in nearly all major measures of coverage of maternal and child health services, along with decreasing trends in child mortality (12).

Here, we estimate changes in maternal mortality rates across the first 9 years (2014–2023) of this HSS initiative across the district. We discuss a range of health interventions that may have contributed directly or indirectly to reducing maternal mortality, recognizing the unlikelihood of any single cause. Explaining the core drivers of changes in maternal mortality remains a fundamental question for global health science, and especially for setting priorities related to gender equity.

## METHODS

A health system strengthening intervention in one rural district in Madagascar was initiated in 2014 through a collaboration between a health care NGO (“Pivot”) and the Ministry of Public Health.

Ifanadiana District, located in southeastern Madagascar in the Vatovavy region, in 2014 had an estimated population of 148,000 residents, in 13 communes and 195 *fokontany (*Madagascar’s smallest administrative unit). The model system was based on integrating 1) strengthening in system “readiness” as a whole, using the WHO’s 6 building blocks: service delivery, health workforce, information systems, medicine and supplies, financing and governance, 2) strengthening vertical disease- or health condition-specific programs, and 3) a platform for health data collection. The health system was strengthened at all Ministry of Health levels: community health work in the 195 *fokontany*, health centers in the 13 communes, and at the district hospital. Detailed descriptions can be found elsewhere (14)(12). HSS activities began in four of the 13 communes initially in 2014 and were rolled out across the whole district by 2021. Following results from a baseline survey conducted prior to initiation of services, maternal and child health were among the first foci of the intervention. Estimates of facility deliveries were 18% at baseline (8). In the first 4 years of operation (2014–2018), strengthening of maternal care included training health facility workers to recognize and address maternal and neonatal emergencies (13), ensure health facilities had essential supplies and trained, supervised staff, and removal of user fees (15). Later HSS activities included creation of maternal waiting homes for higher-risk pregnancies; liaising with and incentivizing traditional birth attendants to engage with the formal system; safe birthing kits; and expanding community health worker (CHW) services to include reproductive health services, malaria treatment for pregnant women and referrals to antenatal care (ANC). This last activity addressed geographic barriers to care seen for those farther than 5k from a health center, which may have prevented antenatal care and delivery by a trained attendant (16–18). Facility-based birth estimates rose to 30% by 2023(19). Box 1 provides details of some interventions targeted specifically at strengthening maternal care. These components, focusing on the 3 delays model (delay to seek care, to arrive at the facility, to access adequate care once at the facility), represent many of the important evidence-based aspects of maternal care that reduce maternal mortality.

**Box 1.** Maternal health interventions and supporting health system activities.

| **Area** | **Essential components** |
|---|---|
| ***Maternal health interventions*** |  |
| **Family planning** | Community education and counseling; contraceptive provision at community and health center levels; staff and CHW training and supervision |
| **Prenatal care** | Community-based pregnancy testing and referral; facility-based and outreach antenatal care; community-based follow-up after missed visits; maternal nutrition support; HIV/STI testing, and screening pf high-risk pregnancies, including diagnostic testing and ultrasound |
| **Intrapartum care** | Maternal waiting homes; traditional birth attendant support to accompany women for facility delivery; delivery equipment and supplies; training and clinical mentoring in routine and emergency obstetric care at health centers and the district hospital; social kit and food package |
| **Postnatal care** | Community-based postpartum follow-up; maternal and newborn care kits; psychosocial support |
| ***Supporting health system activities*** |  |
| **Financial and geographic access** | Removal of user fees; ambulance transport and referral support; community-based services, |
| **Service capacity and quality** | Staffing, training, and supervision; medicines and supply chains; facility construction, renovation, and equipment; maternal health information systems, data reviews, and maternal death audits |

### Statistical Analysis

In 2014, a population-representative household study was conducted to capture baseline data ahead of the initiation of the HSS initiative. The study was converted to a longitudinal household survey in 2016; the Ifanadiana Health Outcomes and Prosperity longitudinal Evaluation (IHOPE). In 2023, as HSS activities began expanding from Ifanadiana District to the entire Vatovavy Region, a new sample population-representative household study (“Vatovavy Baseline”) was conducted in the three districts of the region, using the same methods as the original. Because the methods for 2014 and 2023 were identical, we use these two cross-sectional datasets captured in Ifanadiana District to compare population-level estimates over this time span; 2014 representing a baseline for Ifanadiana and 2023 representing a fully implemented HSS. By chance, 10 households were represented in both studies. We used methods aligned with the Demographic Health Surveys (DHS) (20) to facilitate comparisons with international estimates. Each time, a two stage random sample was collected—80 clusters were selected at random from the most recent census data, and within those clusters, 20 households were selected at random to participate. Households were sampled without replacement. Professional data collectors hired and supervised by the Institut National de la Statistique, Antananarivo, Madagascar (INSTAT) conducted face-to-face interviews with de facto household members ages 15-49 (female) and 15-59 (male) using standardized survey questionnaires.

We used the direct sisterhood method to estimate maternal mortality and pregnancy-related mortality. Women were asked about all of their female siblings (sisters), whether they were alive or dead, and if deceased, whether they had died within two months after the end of a pregnancy. Estimates were based on standard DHS definitions of maternal mortality rate (# maternal deaths in ages 15-49/1000 women of the same age) and ratio (# maternal deaths in women ages 15-49/100,000 live births in the same age and period). Maternal mortality rates are standardized by age group. A 7-year history was used for both 2014 and 2023 data. Maternal mortality ratio is calculated by dividing the age-standardized maternal mortality rates by the general fertility rate for a 3-year history. As described by DHS, the maternal mortality rates are estimated as the number of maternal deaths in sisters of the interviewed women in each age group divided by the number of person-years of exposure of dying in the sisters in that age-group. Century month code (CMC) was used to construct birth dates, death dates, and imputed ages to determine both ages at death for those who died, and exposure time that individuals contributed to 5-year age categories (15-19 through 45-49) within the 7-year history(21). Estimates in earlier papers by the same research team (13,19) used different methods; specifically, a 6-year birth history and/or direct death date estimates, to directly compare with Madagascar’s data from other surveys. A percentile bootstrap test method (22) was used to calculate confidence intervals around our 2014 and 2023 estimates and their difference. For each wave, we used cluster sampling with replacement of the 80 clusters per wave to draw 1000 replications. Maternal mortality was calculated for each iteration, using sampling weights but keeping fertility rates fixed at each point estimate for each wave of data; the resulting distribution was used to construct the 95% confidence intervals. Bootstrap confidence intervals of the difference were used as the basis for statistical inference; CIs excluding 0 were considered evidence of statistical significance. We estimated the contribution of changes in fertility to the MMR using a Jain counterfactual decomposition method (23).

In 2016, the DHS questionnaires changed to provide information on whether a deceased woman died of violence or in an accident, which would not be considered attributable to the pregnancy, excluding those deaths from the definition. The term “maternal mortality” was then re-defined to include only those who did not die of violence or accidents, while “pregnancy-related mortality” became the new definition of all deaths in pregnancy. Because that information was not captured in 2014, we calculated the 2023 data to both include and remove those data and present both for comparison. We use the original definition of “maternal mortality” used in 2014. For the rest of the paper, the words “maternal mortality” refer to all deaths regardless of the cause in pregnancy or up to two months (24) following.

Typically, maternal mortality using the sisterhood method is estimated at the national level irrespective of household location, at least in part because it is not clear where sisters of the interviewees are living at the subnational level. Notably, we use the sisterhood method at a subnational level to assess maternal mortality in the district. Although we did not have these data for 2014, in 2018 the IHOPE study began asking women whether their siblings were living in Ifanadiana. In 2018, 86% of sisters were listed as having resided in Ifanadiana; in 2023, 89% said they had been living in Ifanadiana. We also conducted a sensitivity analysis on the 2023 data, limiting the analysis to just the sisters who were said to reside in Ifanadiana District.

The household wealth index for 2014 was constructed using principal component analysis from the DHS variables used in Madagascar’s most recent DHS survey. We defined quintiles from the 2014 score distribution. To make the two surveys comparable, we applied the 2014 scoring coefficients to the same variables in the 2023 data, then assigned each 2023 household to the 2014 quintile cut-points. The 2023 questionnaire collected additional asset items, aligned with the latest DHS model questionnaire, but these were excluded so that both years rely on identical indicators. Quintile shares in 2023 therefore describe movement relative to the 2014 distribution, not a new 20% split. A shift toward higher quintiles indicates a rise in household assets since 2014.

Analyses were conducted using Stata versions 18 and 19 with code adapted from the DHS (24)and confirmed using SPSS. Sampling weights to adjust for probability of selection and non-response were calculated and the weight of the survey respondent was applied to all her sisters for all estimates, as is DHS standard. Raw numbers, when presented, are noted as such. Statistical code for the main analysis was debugged with assistance from a large language model; code for the sensitivity analyses was developed with assistance from the same (Claude, Anthropic, claude.ai, version Claude Sonnet 4.5, accessed May-June 2026). All analytical decisions, analysis, verification of results and interpretation were made by the authors. Both the IHOPE study and the 2023 Vatovavy Baseline were reviewed by Harvard Medical School’s Institutional Review Board (16-0347 and 23-0126) and the Comite d’Ethique de la Recherche Biomedicale aupres du Ministere de la Sante Publique a Madagascar (CERBM 041/MSANP/SG/AGMED/CERBM & 134/MSANP/SG/AGMED/CERBM)). Individuals aged ≥15 years provided informed consent prior to individual interviews in both years—verbally in 2014 as per DHS standard, and written in 2023 because the VB survey also included biologic samples.

### Patient and Public Involvement

This study did not include patients, although it may include people who received care from the health system in the study catchment area, and members of the public were not involved in the design of the study or research questions at the time. However, the Ministry of Public Health in Madagascar created a roadmap for addressing maternal mortality in 2014, and researchers met with members of the MOPH at the national and local levels during study and questionnaire design for their input. Interview pilots were done prior to field work; members of the public who participated in the pilots occasionally provided feedback about the questionnaires. At data collection, the heads of the *fokontany*, as representatives of the village, were consulted to get their approval for the village to participate. Dissemination of the larger study results was provided in meetings in Ifanadiana District, and specific results were provided back to study participants in select communes by CHWs.

## RESULTS

Descriptions of the study population are available in Table 1. In the 2014 survey, 1573 women in 1132 households with women ages 15 to 49 reported siblings, of whom 3122 were women between 15 and 49 at time of interview, or if deceased, at the time of death. The estimated maternal mortality rate in 2014 was 2.62/1000 with an estimated maternal mortality ratio of 1413/100,000 (95% CI 918-1818). In the 2023 survey, 1594 women ages 15-49 in 1273 households reported siblings, of which 3124 were women between 15 and 49 at the time of interview, or, if deceased, at the time of death. Estimated maternal mortality rate in 2023 was 1.02/1000, with an estimated maternal mortality ratio of 606/100,000 live births (95% CI 305-945—Table 2). This decline (807, 95% CI 201-1280) was statistically significant. Our decomposition analysis showed that 96.5% of the decline was due to factors other than changes in the fertility rate.

**Table 1:** Study population 2014 and 2023.

|  | 2014 |  |  | 2023 |  |
|  | weighted | raw |  | weighted | raw |
|---|---|---|---|---|---|
| Number of women in study | 1604 | 1599 |  | 1744 | 1594 |
| Ages of women in study (interviewed) mean SD--range | 27.9(9.7) | 15-49 |  | 27.3 (9.3) | 15-49 |
|  | weighted | % |  | weighted | % |
| n % 15-18 years | 329 | 20.5 |  | 350 | 20.1 |
| n %19-35 years | 813 | 50.7 |  | 935 | 53.6 |
| n % 35-49 years | 429 | 26.7 |  | 424 | 24.3 |
| n missing age | 33 | 2.0 |  | 35 | 2 |
| **Household wealth quintile** |  |  |  |  |  |
| Poorest | 295 | 18.4 |  | 235 | 13.5 |
| Less poor | 297 | 18.5 |  | 253 | 14.5 |
| Median | 312 | 19.4 |  | 262 | 15.0 |
| More wealth | 342 | 21.3 |  | 595 | 34.1 |
| Wealthiest | 359 | 22.4 |  | 398 | 22.8 |
| **Educational status** |  |  |  |  |  |
| No education, or preschool only | 402 | 25.1 |  | 405 | 21.3 |
| Primary school | 897 | 55.9 |  | 1027 | 58.9 |
| Beyond primary school | 305 | 19.0 |  | 312 | 17.9 |
|  | weighted | raw |  | weighted estimate | raw |
| Weighted Estimate of women in sisterhood sample ages 15-49 at interview or death | 3087 | 3122 |  | 3380 | 3124 |
| Weighted estimate of sisterhood sample who died | 375 | 385 |  | 269 | 250 |
| Ages at death (median [IQR] | 25 | 19-34 |  | 25 | 20-30 |

Footnote: Wealth quintiles are defined by 2014 cut-points. The 2023 values were obtained by applying the 2014 PCA weights to variables available in both surveys, so the 2023 distribution is not expected to be uniform.

**Table 2:** Comparison of maternal mortality rates and ratios 2014 and 2023; including sensitivity analyses.

|  | **Estimated Maternal mortality rate (per 1000 women)** | **Maternal mortality ratio (per 100,000 live births)** | **95% CI of MMratio** |
|---|---|---|---|
| 2014 (CMC method) | 2.62 | 1413/100,000 | 918-1818 |
| 2023 (CMC method, retains violence or accident) | 1.02 | 606/100,000 | 305-945 |
| **Difference** |  | **807** | **201-1280** |
| 2023 (CMC method, leaves out accident or violence) | 0.86 | 515/100,000 | bootstrap CIs not done for sensitivity analyses |
| 2023 only women known to be residents of Ifanadiana | 1.02 | 604/100,000 | bootstrap CIs not done for sensitivity analyses |

Our sensitivity analyses all aligned with our main findings. Limiting our 2023 data to just women who had resided in Ifanadiana, the resulting estimates were MMR of 604/100,000 live births and an unchanged maternal mortality rate of 1.02. When leaving out deaths due to accident or violence, the estimated 2023 maternal mortality rate was 0.86, with a ratio of 515/100,000.

## DISCUSSION

We find that, at baseline, Ifanadiana District had a maternal mortality ratio of 1413/100,000, which was approximately three times the national average of Madagascar, and 2.6 times the average for Sub Saharan Africa (546/100,000)(25). Over a 9 year period in which national level maternal mortality ratios did not change (World Bank estimates 477/100,000 in 2014 and 445/100,000 in 2023(25,26)), we document that the maternal mortality ratio in Ifanadiana experienced a statistically significant decline by 57% to 606/100,000. This is a larger decline than we have found in any other reports of maternal mortality over the same time period anywhere in Africa. Although we do not infer causality, this decline coincided with the roll-out of a health system strengthening intervention. The population is primarily rural, with high rates of poverty, high rates of home-based delivery, and in a region (Vatovavy) with the highest maternal mortality rates reported in the country (940/100,000 per 2018 census data) (19).

The changes in maternal mortality cannot be attributed to lower fertility rates, based on our Jain decomposition. While fertility rates dropped, the number and person-years of women of reproductive age increased, resulting in increases in the total number of births. The estimates of modern contraceptive use have risen by 48% in Ifanadiana since 2016 from 29% to 43% in 2023.

Though our analyses do not allow for inferring the cause of these reductions with statistical confidence, a range of health system factors may have played roles in this reduction. Ward et al in 2023 found that integrated interventions were key to achieving the global goal of maternal mortality ratios of 70/100,000 by 2030 (20). Individual interventions targeted at increasing facility-based delivery and quality of care at facilities were important in that analysis, but the integration of these with enhanced facility services, family planning and community-based interventions (such as antenatal care and skilled birth attendants at home delivery) were key. Pivot and the MoPH deliberately strengthened the health system across multiple levels of care and integrated multiple systems to do so. For pregnant mothers, these interventions included the range of building blocks of HSS from staffing to infrastructure; medical supplies; and removal of financial barriers from community health to primary care; to hospital based surgical services and emergency referral systems. Over the 9 years of the study, other actors in the district, funded by USAID and the World Bank, also added supports to the health system; for example, the PAUSENS program (2014-2017) provided services for women attending ANC, delivery or postnatal care, and the Mikolo project (2014-2018) supported a CHW program for 8 communes with villages more than five kilometers from a health center. With the improvements in antenatal care, facility delivery and safe birthing kits, fee removals and care provision in the more remote areas, we have been able to document statistically significant improvements in maternal mortality despite a population that still predominantly favors birth outside of a health facility. This integrated approach allows focus beyond simple increase in facility delivery, providing support and continuity of care to those delivering either at home or in facilities. A recent evaluation showed statistically significant increases in prenatal care, deliveries, and postnatal care as a result of these HSS interventions from 2014 to 2023 (12). In addition to the direct factors mentioned above, other, indirect mechanisms may have played a role. Pivot and the MoPH introduced several health interventions that increased coverage of maternal and child health services, and increased overall contact of women with the formal health system across the continuum of care from pregnancy to postnatal care. For example, treatment of under-five children in primary care facilities increased fivefold (from 0.5 in 2013 to 2.5 per capita year in 2023)(12). Mothers accompanying these children will, thus, have increased frequency of contact with the health system overall.

A limitation of this study is that the sampling weights are calculated differently between the 2014 and 2023 waves of data collection. In 2014, our sample selection was stratified based on Pivot’s initial catchment area vs. the rest of district, whereas in 2023, because many of the health system strengthening activities were functioning throughout the district, there was no stratification. Thus, the 2014 sampling weights are stratified and those from 2023 are not. However, these differences were taken into account during analysis, and should not impact results. Another limitation is that it was not possible to determine which sisters had lived outside of Ifanadiana in 2014; however, both the 2018 and 2023 IHOPE surveys demonstrated only a small percentage of external sisters and the sensitivity assessment revealed very minor effects on estimates when limiting the analysis to only resident sisters. Additionally, our estimates are reliant on the knowledge of the interviewed household members of their sisters’ pregnancies and deaths, so underestimates of maternal mortality are possible when sisters are out of touch or die very early in a pregnancy. Finally, other socioeconomic factors besides health system strengthening may be a factor in women’s survival. Although age and education distribution are not qualitatively different in the samples of those interviewed between 2014 and 2023, a greater proportion of households with women of reproductive age are in the second highest wealth quintile in 2023 compared to 2014 (34.1% vs 21.3%, Table 1). On the other hand, increased household wealth may be a downstream effect of a strengthened health system in and of itself (23), and is one of the outcomes assessed in the IHOPE study. Fee removals, intended to remove the staggering effect of wealth on health care access, have been in place in the intervention catchment since 2014 and across the entire district since 2021. Increased wealth may also lead to better nutrition, access to private transportation and other factors related to maternal survival. Other, unmeasured factors, such as reductions in violence against women, may also have contributed to these changes.

### Conclusion

A rural, low-resource district of Madagascar saw statistically significant declines in maternal mortality at the population level over 9 years, following the deployment of an integrated, multilevel health system strengthening collaboration between a health care NGO and the Ministry of Health.

## Data Availability

A deidentified replication dataset and analysis code used in this analysis will be made publicly available on the Harvard Dataverse belonging to the first author/PI upon publication.

## ACKNOWLEDGEMENTS

The authors thank the participants of both the 2014 and 2023 surveys, and the field data collection teams from Institut National de la Statistique (INSTAT), Madagascar, for their contributions.

## Data Sharing

A deidentified replication dataset and analysis code used in this analysis will be made publicly available on the PI/first author’s Harvard Dataverse upon publication.

## Author Contributions

ACM, MHB, AG: Conceived the study. ACM, SA, MR designed survey data collection forms and methods, SA MR HR RR supervised data collection; ACM, SA MR were responsible for data curation, HR, BR, TN,JF, JAK, S-AB VR. LFC MTR VR FI responsible for administration of the project’s components and contextualization of results;.MHB KF, S-AB. LFC responsible for funding acquisition; ACM, AG, MR, SA developed code; ACM conducted all analyses; MHB reviewed code. ACM, MHB, KF wrote original and all subsequent drafts; ME, FR, AG, FI, SA, RR, JF reviewed and edited subsequent drafts; all authors reviewed and approved the final draft. ACM is the guarantor.

